# Concurrent declines in health, nutrition, and energy indicators in Cuba: a nationwide multi-source analysis, 1980-2026

**DOI:** 10.64898/2026.12.29.26371725

**Authors:** Benjamin Q. Huynh, Lianet Vazquez, Elizabeth T. Chin, Amir M. Mohareb

## Abstract

Cuba’s public health system is facing unprecedented sociopolitical and environmental pressures. We analyzed data on health indicators, food supply, energy consumption, and satellite-based nighttime lights in Cuba from 1980 to the latest date of data availability. By 2025, age-standardized all-cause mortality, infant mortality, and incidence of tuberculosis and syphilis resurged to levels not seen since 2000. Healthcare workforce and medical supplies declined steadily. Low birthweight rates rose to levels not seen since the 1990s, inversely correlated with changes in estimated food supply (*r* = -0.51). Estimated fuel and cargo imports fell by 55% and 63% from 2019 to 2026. Nighttime radiance fell 65% from a 2017-2019 baseline to 2026. These findings indicate that unfettered access to humanitarian aid and equitable distribution of resources within Cuba are urgently needed to avert further collapse of the healthcare system.

---

The public health infrastructure in Cuba is beset with numerous challenges owing to geographic, environmental, and socio-political changes over many decades.^1,2^ The U.S. embargo against Cuba is among the longest running trade embargos in modern history, at various times severely limiting agricultural and pharmaceutical trade with the import-dependent country.^3,4^ In 2021, the U.S. heightened sanctions by imposing strict prohibitions on foreign assistance and financial transactions. These sanctions compounded social and political unrest in the context of the COVID-19 pandemic and deepened Cuba’s worst economic crisis in decades, resulting in rising inflation and energy shortages. In 2026, the U.S. imposed an energy embargo on Cuba by instituting a military blockade against oil tankers approaching the island.

Observational and ecological studies have suggested an association between economic sanctions and worsening public health metrics around the world.^5,6^ An analysis of the Global Sanctions Database between 1971 and 2021 found that early child mortality increases up to 8.4 log points in response to sanctions, particularly when imposed by the U.S.^7^ Restrictions in the importation or availability of food, essential medicines, medical equipment, and electricity are especially likely to cause deleterious health effects.^6^

Despite facing sanctions and other economic challenges, Cuba’s public health system has historically served as a successful model amongst low- and middle-income countries (LMICs), leading in biotechnology innovations such as vaccine development,^8–10^ maintaining infant mortality rates as among the lowest in the Western Hemisphere as of 2016,^11^ and deploying physicians to remote regions of the world in response to epidemic emergencies or other local health needs.^12,13^ Even amid economic downturns, Cuba has prioritized investing in public health by expanding primary care services and maintaining universal access to healthcare.^14^

However, the extent to which these public health successes have endured remains unclear. Recent reports indicate the current era of financial and trade sanctions, in concert with sociopolitical pressures and extreme weather events such as hurricanes, has been characterized by shortages in food, medicines, and medical equipment.^15^ There are limited published analyses of the population-level changes in energy and health indicators in Cuba in recent years. Such analyses are particularly needed given the 2026 intensification of U.S. sanctions on the island nation. The objective of this study was to integrate time-series data on health, food, and energy indicators to contextualize post-COVID-19 events on public health in Cuba.

## Results

All-cause and age-standardized mortality in Cuba rose from 2019 to 2025, with increases of 46% (from 9.7 to 14.2 per 1,000) and 24% (from 4.6 to 5.7 per 1,000), respectively. Age-standardized mortality from heart disease increased 40% (from 108.5 to 152.0 per 100,000) from 2019 to 2025, with deaths from accidents and cerebrovascular disease increasing by 30% (from 24.9 to 32.4 per 100,000) and 21% (from 39.7 to 48.2 per 100,000), respectively (Figure 1). Deaths from cancer stayed relatively stable, with an increase of less than 1% (from 112.0 to 112.2 per 100,000). Infant mortality rates rose 98% from 2019 to 2025 (from 5.0 to 9.9 per 1000 live births). Comparing 2017–2019 with 2023–2025, incidence of syphilis and tuberculosis increased by 89% (from 41.8 to 79.2 per 100,000) and 67% (from 5.6 to 9.4 per 100,000), respectively.

**Fig 1:**
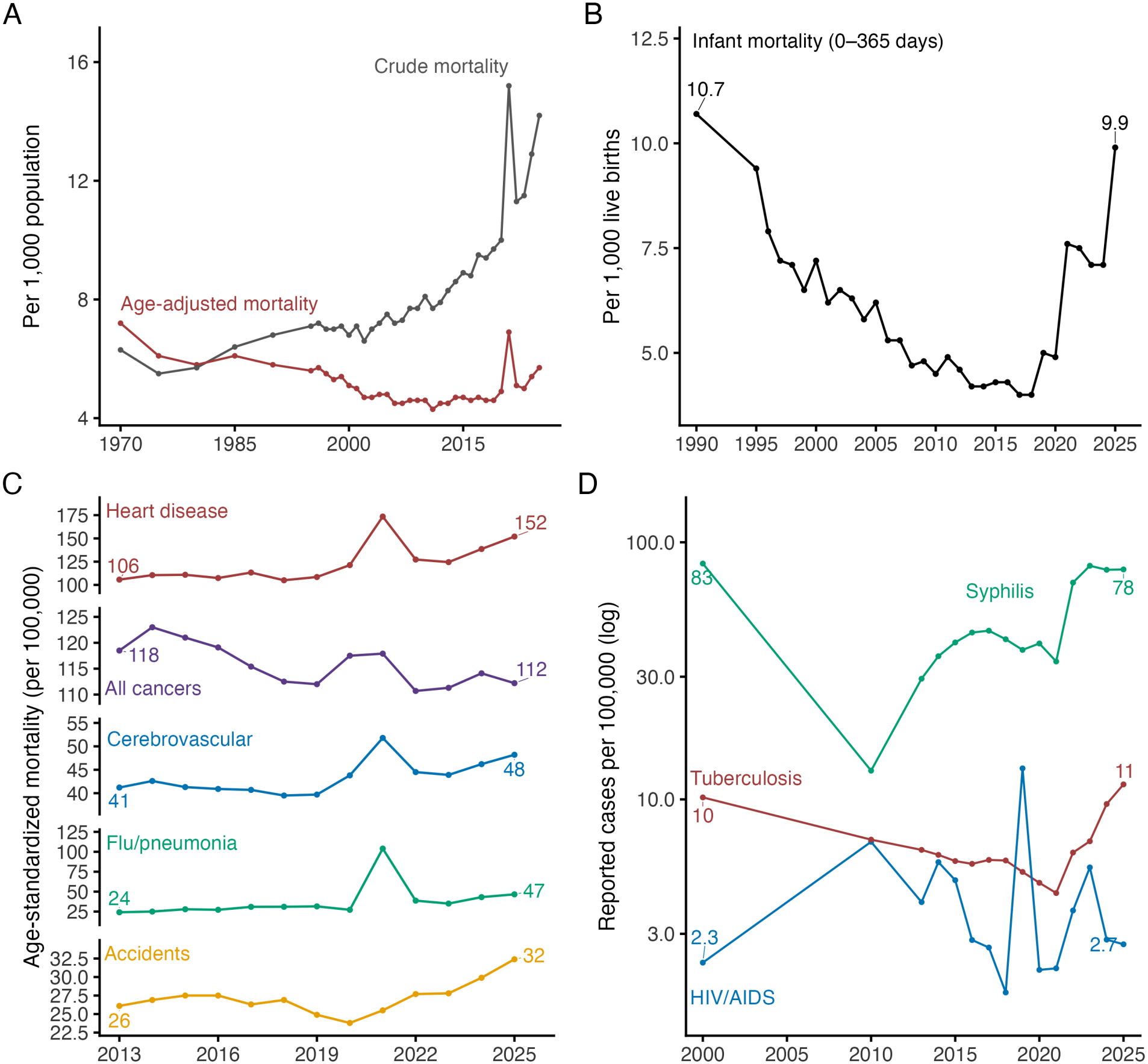
Cuba’s mortality and communicable disease trends. (A): National age-standardized and crude mortality per 1000, 1970-2025. (B): Infant mortality rates per 1,000 live births. (C): Age-standardized mortality (per 100,000) for the five leading causes of death by 2025 count. Labels indicate values at start and endpoints (D): Reported case incidence (per 100,000, log scale) for tuberculosis, HIV/AIDS, and syphilis. HIV/AIDS = Human Immunodeficiency Virus / Acquired Immunodeficiency Syndrome.

National low-birthweight prevalence historically declined since the 1990s, but experienced a resurgence in recent years, with rates rising from 5.4% in 2019 to 8.0% in 2025 – levels not seen since 1994 (Figure 2). Apparent food supply followed an inverse trend of declining in the 1990s and increasing through the 2010s. Low-birthweight rates and food supply rates track closely, with a raw Pearson’s correlation of *r* = -0.93, and a first-difference correlation of *r* = - 0.51. Reported non-tanker imports of cargo decreased 63% from 2019 to 2026.

**Fig 2:**
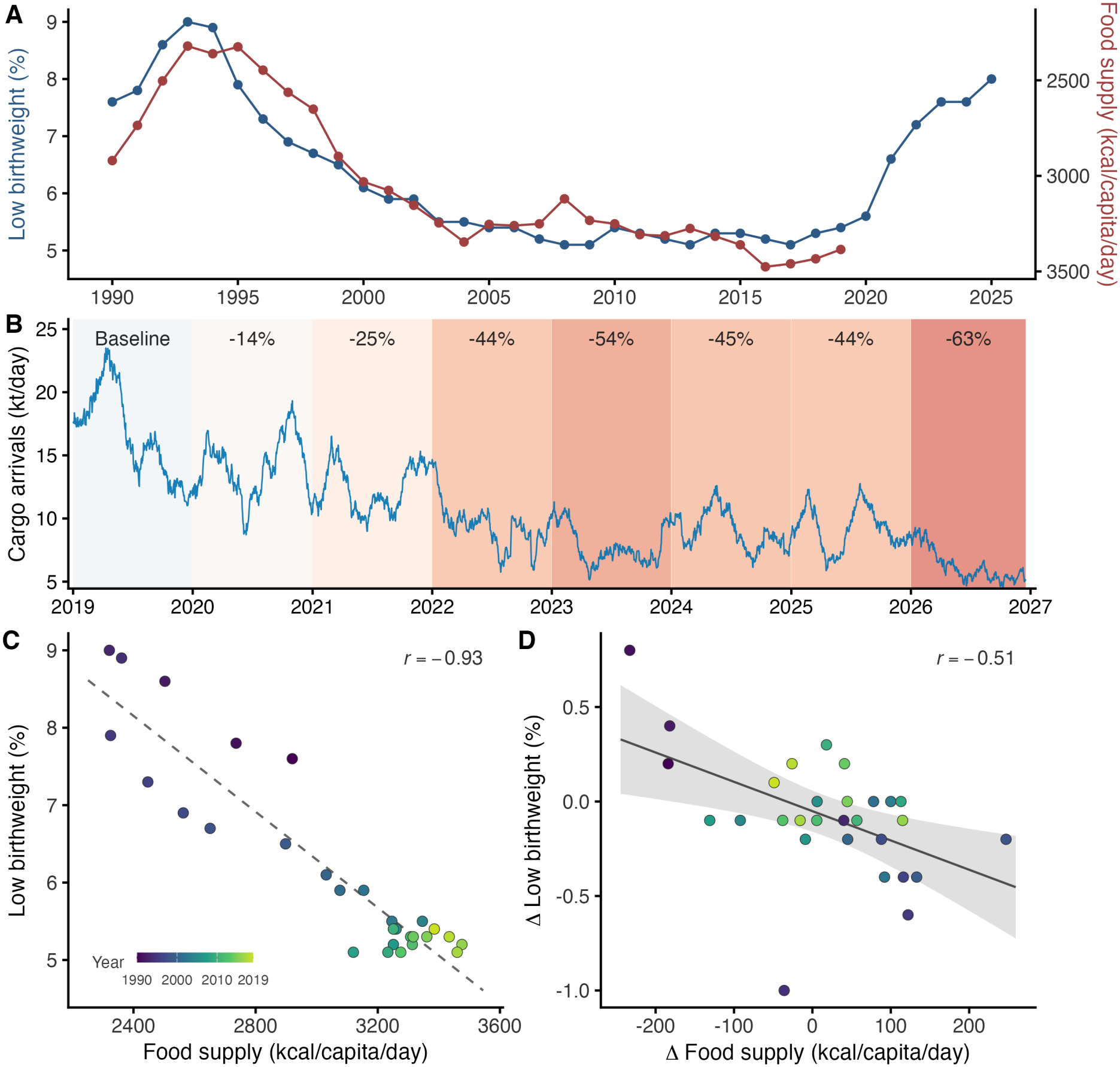
Low birthweight rates and food supply. (A): National low birthweight rates (blue) and daily food supply per capita (red), representing average daily food supply via FAOSTAT, not accounting for actual intake or distributions. (B): 60-day rolling mean of national non-tanker cargo arrival capacity (defined as cargo from shipments classified as dry-bulk, container, or general cargo) from public ship transponder data, 2019-present. Shaded annual colors indicate percent change in mean capacity compared to 2019. (C): Scatterplot between food supply and low birthweight rates, where each point is a year. (D): Scatterplot between changes in food supply and low birthweight rates, where each point is a year. *r* = Pearson correlation; kt/day = thousand tons per day; FAOSTAT = UN Food and Agriculture Organization statistical database.

Cuba’s population fell 14.4% from 11.2 million in 2019 to 9.6 million in 2025 (Figure 3). The clinical workforce fell even more sharply, by 24% (from 479,623 to 365,515 personnel), with physicians decreasing by 26% (from 97,202 to 71,635) and driving physician density down 14%, from 86.6 to 74.7 per 10,000. Similarly, nurse and midwife density fell 17% between 2010 and 2020 (from 9.1 to 7.6 per 1,000), the latest year available. Rates of emergency room visits and hospital admissions decreased 29% (from 1.58 to 1.13 per capita per year) and 39% (from 14.0 to 8.6 per 100) respectively from 2019 to 2025, while outpatient visits increased 39% (from 7.7 to 10.7 per capita per year). Imports of medical supplies also declined, with pharmaceutical imports decreasing 48% by 2025 from a 2016-2018 average of $195 million to $101 million in constant 2024 US dollars, and medical instruments decreasing 62% from $131 million to $50 million.

**Fig 3:**
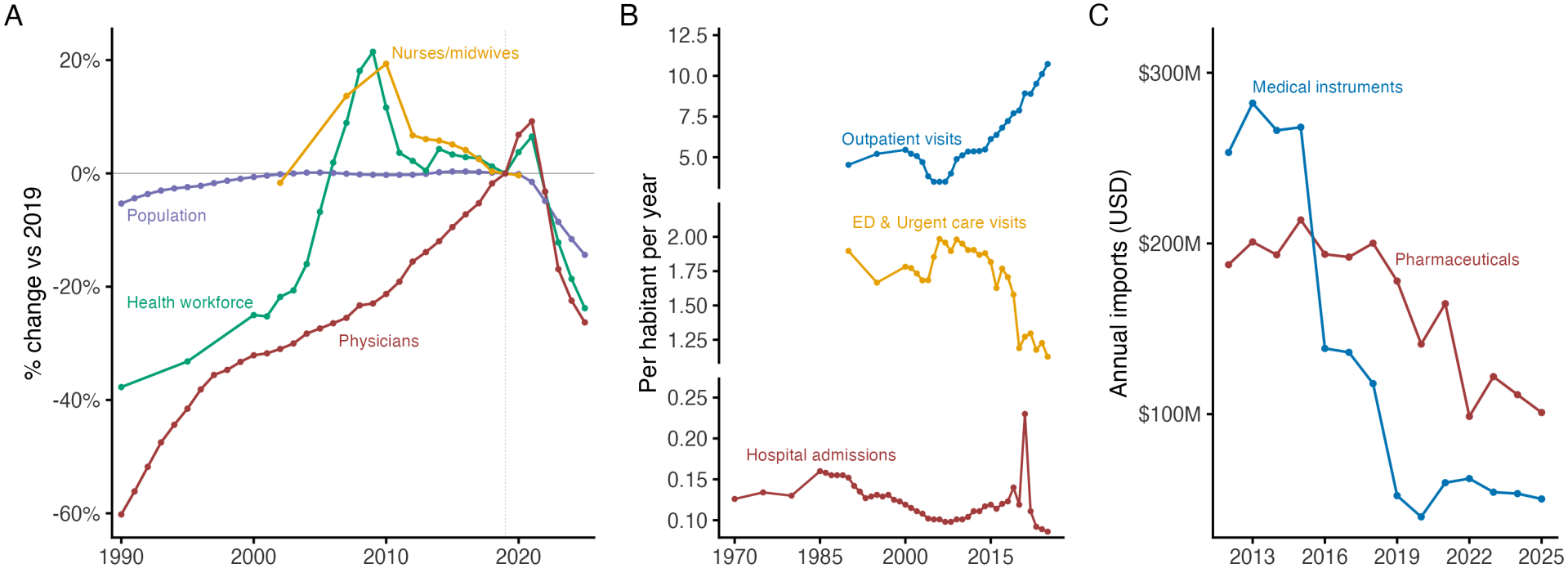
Cuba’s health-system capacity decline through 2025. (A): Population and health workforce, measured in relative change vs 2019 baseline values. (B): Annual service utilization per inhabitant, measured in outpatient consultations (consultas externas), emergency / urgent visits (cuerpo de guardia), and hospital admissions. (C): Annual imports of pharmaceuticals and medical instruments, measured in constant 2024 USD from 2012-2025.

Apparent consumption of petroleum declined by 23% from a 2015-2018 baseline of 168 thousand barrels per day (kbpd) to 128 kbpd in 2025, corresponding to 15% (from 119 to 101) and 43% (from 49 to 28 kbpd) decreases in estimated imports and domestic production, respectively (Figure 4). Reported tanker import flow declined steadily over time, decreasing by 55% (from 105 to 47 kbpd) from 2019 to 2026. During 2016-2021 – the only timeframe for which partner-level customs data for Cuba exist – Venezuela was the top exporter, providing 74% of Cuba’s petroleum imports. As of 2025, imports accounted for 78% of Cuba’s total petroleum consumption.

**Fig 4:**
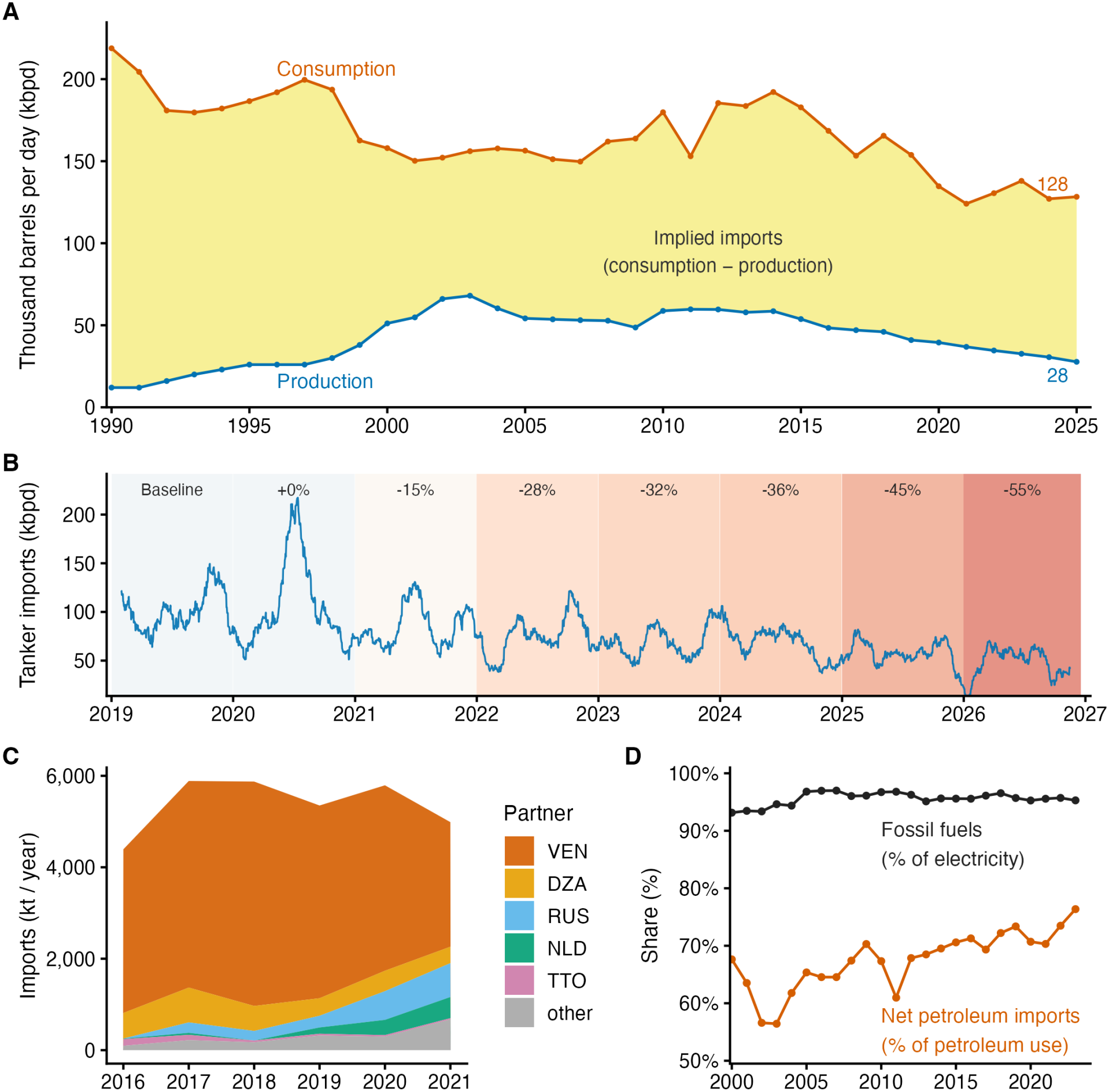
Decrease in energy imports to Cuba. (A): US Energy Information Administration estimates of domestic consumption and production of petroleum products within Cuba, 1990-2025. (B): Estimated energy imports from daily tanker arrivals to Cuba, via public ship transponder data. Blue line represents 60-day rolling mean; shaded annual colors indicate percent change in mean imports compared to 2019. (C): Cuba’s reported petroleum imports by partner country from 2016-2021. (D): Fossil fuel share of Cuba’s electricity and net import share of its petroleum use, 2000-2023. kbpd = thousand barrels per day.

National nighttime lights, measured as population-weighted median nighttime radiance, fell 65% (Interquartile Range: [-85, -36]) below its 2017-2019 baseline during January through October 2026 (Figure 5). Among the analyzed population, 95% lived in regions where nighttime lights decreased during this period, with 71% of the population living where nighttime lights decreased by at least 40%. We observed geographic disparities in nighttime radiance, where the darkening ranged from declines of 87% in Granma, 83% in Santiago de Cuba, and 83% in Guantánamo to a 32% decrease in Havana, the least affected province. The 2026 collapse in nighttime lights represents lower nighttime light intensity than every prior shock from 2012-2025, including the August 2022 Matanzas terminal fire and the October 2024 national blackout.

**Fig 5:**
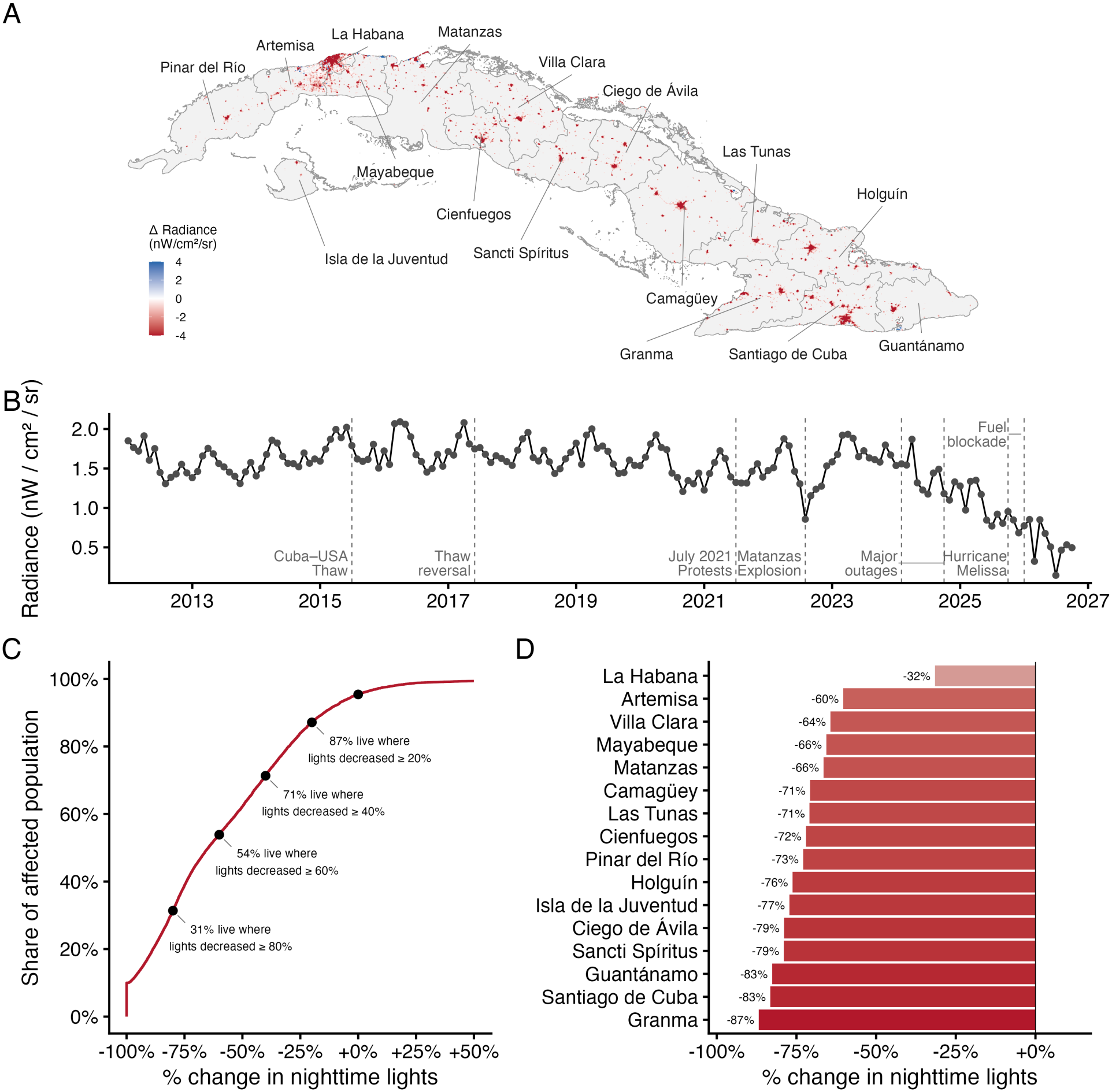
Collapse in nighttime lights across Cuba (2017-2026). (A): Colors indicate per-pixel changes in nighttime radiance between 2026 and a baseline period aggregated over 2017-2019. (B): National median nighttime radiance from 2017-2026. (C): fraction of Cuba’s population living where nighttime lights decreased by a given magnitude between 2026 and 2017-2019. (D): change in nighttime lights by province between 2026 and 2017-2019.

## Discussion

In this nationwide ecological study in Cuba, we found major declines in key indicators in health, food, and energy over the past decade. The first major finding is that the deterioration in health metrics appeared to be nearly all-encompassing across diverse health indicators, including outcomes in cardiovascular disease, neonatal health, infections of public health importance, accidents and injuries, and total survival. The second major finding is the limitation in healthcare delivery as evidenced by a decline in the healthcare workforce and a measured drop in importation of medical supplies. Finally, we demonstrate that the declines in health outcomes track closely with large-scale shocks to the nation’s nutritional and energy infrastructure: we showed a close correlation between food supply and low birthweight, while the analysis of energy availability and usage also demonstrates the reach of these effects within the island nation.

Most of the trends identified in this study, including the rise in infant mortality, low birthweight, cardiovascular deaths, and infections of public health importance, occurred during the study period of 2019 – 2025. These declines all reversed years or decades of achievements in population health, most notably with an increase in all-cause mortality from 9.7 to 14.2 per 1000 and age-standardized mortality from 4.6 to 5.7 per 1000 in the six-year observational period.

There are several possible explanations for the health shocks observed. First, the COVID-19 pandemic could have contributed to the increase in child mortality and low birthweight rates we observed through possible disruptions to routine care, as well as rationing or redistribution of available resources.^16,17^ Studies in other settings have documented a post-COVID increase in infections of public health importance arising from disruptions to screening and treatment, as well as heightened cardiovascular mortality arising from increased risk of cardiovascular events.^18,19^

Second, the tightening of the US economic embargo against Cuba in 2021 may have worsened health outcomes. A 1997 report had already established the embargo’s detrimental effects on Cuba’s medical and food imports, shrinking energy supply, increase in low birthweight, and reduction of surgical and other inpatient services by up to 45% in the aftermath of the fall of the Soviet Union and resulting economic crisis.^20^ The declining health trends we observed predate the oil embargo of 2026, indicating the metrics outlined here may yet worsen if the underlying public health infrastructure is further damaged.

Third, domestic fiscal priorities and activities have come under scrutiny as a possible catalyst of public health decline, with public health expenditures relative to GDP falling during 2009-2018, and investment authority increasingly concentrated in GAESA, the armed forces’ business conglomerate.^21,22^ Decreased public health expenditures may explain in part the decline in imports of medical supplies we observed after 2018, despite the earlier easing of economic sanctions.^23^ Disinvestment in health and economic conditions may have also contributed to the decline in the healthcare workforce, potentially contributing to worsening health outcomes.

Lastly, availability of reliable sources of energy is a critical prerequisite for public health.^24,25^ Quality of healthcare is associated with access to electricity, as facilities require electricity for the operation of medical devices, laboratory services, radiology machines, dialysis, intensive care unit devices, as well as the safe transport and storage of medications, vaccines, blood products and emergency response equipment.^26,27^ Reliable energy is necessary for the functioning of other key elements of the public health system, including water and wastewater treatment, climate control, and digital communications.^28^ We found sharp declines in both energy availability, as measured by a 55% decrease in tanker imports, and energy usage, as shown in the decline in nighttime lights, which impacted the majority of people in Cuba during the study period. Our finding of geographic disparities in nighttime darkening suggest disparate impacts to rural areas, where health systems are disproportionately impacted by energy cuts.^27^ The steep decline of nighttime lights during 2026 was unprecedented even in comparison to blackouts during past hurricane exposure, grid shutdowns, and a major port explosion (Figure 5) – continuation of the fuel blockade will likely have dire downstream impacts on energy and public health.

The findings of this study should be interpreted within limitations of the data sources and study design. The food supply metric measures national dietary caloric availability, measuring overall supply rather than per capita consumption, and therefore does not account for how food is used or distributed across the population. The non-tanker cargo metric, used for years 2019-2026, includes non-food commodities and is therefore a proxy for food rather than a direct estimate. Nighttime radiance is a proxy for electric lighting and does not directly measure electricity usage, economic activity, or health infrastructure. Cuba’s historical dependence on Venezuela for petroleum imports has likely been threatened within recent years beyond what our data can show, arising from U.S. intervention and control over Venezuelan oil in 2026.^29^ Because nighttime radiance measurements below the sensor’s limit of detection cannot be reliably distinguished from noise, our analysis comparing nighttime radiance from 2026 to 2017-2019 was restricted to pixels with measurements within the limit of detection, equivalent to about two-thirds of Cuba’s population. Population-based estimates of nighttime lights therefore exclude areas where nighttime lighting is not measurable, such as remote, rural regions. Our reported metrics of the clinical workforce population may be overestimated, as Cuba sends a large portion of its clinicians abroad while still including them in the reported registry of health workers. The decline in clinician workforce and disinvestment in health infrastructure may have also reduced capacity for public health surveillance and screening, meaning our reported metrics may understate mortality and morbidity. Lastly, our study is descriptive rather than causal – we describe temporal trends of critical health indicators and determinants, but lack the high-resolution data to draw causal inferences.

Several population health metrics in Cuba have deteriorated in the period between 2019 – 2025, in some cases reversing decades of public health progress. These trends have occurred in parallel with large-scale shocks to the nation’s nutritional and energy infrastructure, as characterized using data on food and petroleum importation and nighttime lights. Both internal and external sociopolitical and environmental forces are likely contributors to these trends. Recovery will need unfettered access to food, medical, and energy resources, all of which are critical for the healthcare system, and improved distribution of resources within the nation. There is a critical need for immediate relief of U.S.-imposed sanctions which currently prevent importation of food, energy, and medical supplies, and improved distribution of resources to the population on the island.

## Methods

### Analytic Overview

Our overall approach consisted of compiling publicly available data related to population health indicators, health infrastructure, as well as supply, production, and imports related to food and energy. We draw temporal comparisons of indicators between the most recently available data as of 2026 and baseline periods prior to the COVID-19 pandemic.

### Data

We acquired data on annual health outcomes from Cuba’s Ministry of Public Health Annual Health Statistics editions 2014-2025, with data on health outcomes in categories such as cause-specific mortality, healthcare workforce, service utilization, infant health, and infectious disease incidence spanning 1980-2025. We used the World Bank’s World Development Indicators dataset for annual population of nurses and midwives and a United States consumer price index to convert all monetary values to constant 2024 USD. We used data from United Nations Trade and Development (UNCTAD) for annual medical supply imports from 2012 to 2025.

For national food supply data, we used the Food Balance Sheets from the FAOSTAT tool of the Food and Agriculture Organization of the United Nations (FAO), spanning years 1961-2019. For daily port call records, we used the International Monetary Fund’s PortWatch data tool from January 2019 to December 2026, which estimates the shipment of goods, measured in metric tons, for each ship arriving at a port. Specifically, PortWatch categorizes shipments as tankers, dry-bulk carriers, container vessels, and general cargo carriers, which we used to identify food and energy shipments.

Data on Cuba’s petroleum production and consumption (1980-2025) was acquired from the United States Energy Information Administration’s (EIA) International Energy Statistics dataset. Data on fossil fuel as share of total electricity was sourced from Our World in Data’s energy database (2000-2023).

We obtained nighttime lights data from NASA Land Atmosphere’s Daily Visible Infrared Imaging Radiometer Suite (VIIRS) Black Marble VNP46A3 product, from January 2012 through October 2026. VNP46A3 provides monthly measurements of nighttime lights (both visible and near-infrared), corrected for moonlight and atmospheric conditions. VNP46A3 outputs are in 10°×10° gridded tiles with each cell roughly 500m per side. For gridded population data, we used WorldPop’s 2020 100m resolution data for Cuba.

### Analysis

We extracted public health indicators from Cuba’s Ministry of Public Health Annual Health Statistics reports using Portable Document Format word extraction tools for all reports from 2014-2025. Specifically, we extracted the following categories: total population, crude and age-standardized all-cause mortality, infant mortality rate, low birthweight rate, total clinical staff, physicians and dentists per 10,000, external and emergency consultations, hospital admissions, cause-specific mortality, and communicable disease incidence. To account for indicators being retroactively updated, we resolved same-year discrepancies between versions by selecting values from the most recent edition. To validate our extraction pipeline, we manually verified all extracted data against the original reports. Medical supply imports were compared from 2025, the latest available, to a baseline average from 2016-2018, the earliest years from which there are available reported trade data from Cuba.

We extracted apparent per-capita food supply for 1990-2019 from the FAO Food Balance Sheets, which FAO derives from production, imports, exports, and stock variation. As a proxy for food supply data from 2019-2026, we constructed a daily food-vessel arrival time series using PortWatch data by summing the per-arrival cargo estimates of dry-bulk carriers, container vessels, and general cargo carriers at each of Cuba’s seven international ports.

Temporal analysis of Cuba’s apparent petroleum consumption was constructed from the EIA’s International Energy Download, where implied imports were calculated as consumption minus domestic production from 1990 to 2025. Daily tanker arrival series were constructed from PortWatch data by filtering to vessel type “tanker,” summing per-arrival payload estimates across all seven Cuban ports per day, then converting the payload estimates from metric tons to thousand barrels per day. Conversion from metric tons to barrels was done using a factor of 7.13 barrels per ton, calculated as a weighted average based on the distribution of Cuba’s fuel product usage (see Supplement for details). For all PortWatch data (both tanker and non-tanker categories), daily series were smoothed with a 60-day rolling mean. We calculated relative differences from PortWatch data as percentage changes from baseline values in 2019; for the year 2026, which lacked full-year data, we only compared matched months from 2019 to account for seasonality.

To calculate the change in lighting from 2026 to a baseline period of 2017-2019, we compared pixels whose monthly radiance exceeded 0.5 nW·cm⁻²·sr⁻¹ in at least 24 of those 36 baseline months, as 0.5 nW·cm⁻²·sr⁻¹ cutoff is the documented detection limit for nighttime lights. Specifically, we calculated the per-pixel median radiance across January through October 2026 and calculated the percent change against the 2017-2019 baseline median, using only months January through October to account for seasonality. We calculated province-level changes using a population-weighted median to weight radiance changes more highly in areas that were more densely populated.

## Data Availability

All data sources used are publicly available and described in the manuscript.

## Supplementary Appendix

### Methods and materials

#### Petroleum-volume conversion factors

For PortWatch tanker data, imports are reported in tons, rather than barrels. For easier visual comparison with the petroleum data from the US Energy Information Administration (EIA), we converted the PortWatch tonnage to barrels. To do so, we used conversion factors from specific petroleum products to barrels, building a Cuba-specific conversion factor *f* based on how much of each product Cuba uses:

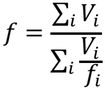

f_i_ is the barrels-per-tonne factor for product i, and V_i_ is the volume of product i consumed by Cuba. We obtained f_i_ from the UN Energy Statistics Yearbook 2022^1^ (motor gasoline: 8.50 barrels per tonne, kerosene-type jet fuel: 7.77, other kerosene: 7.77, gas/diesel oil: 7.23, fuel oil: 6.62, liquefied petroleum gas: 11.65). We calculated V_i_ from Cuba’s mean consumption of each product from 2015 to 2019, via the EIA International Energy Statistics^2^ (motor gasoline: 5.6 thousand barrels per day, jet fuel: 1.8, kerosene: 2.0, distillate: 34.5, fuel oil: 44.9, LPG: 4.6). Taken together, this resulted in an aggregate conversion factor *f* of 7.13 barrels per tonne.

#### Nighttime lights data

From the nighttime lights data, we used the four VNP46A3 tiles covering Cuba: h09v06, h09v07, h10v06, and h10v07. We removed pixels marked by the dataset as low quality, cropped the tiles to a 10km buffer border around Cuba’s boundaries, then resampled values onto a fixed grid to preserve spatial stability over time.

Our primary analysis set a requirement that a pixel must be lit in at least 24 of 36 baseline months. As a robustness check, we varied this condition, changing 24 months to 12, 18, 30, and 36, finding the population-weighted median change in nighttime lights varied from -65.4% to -63.6% (Supplementary Table 1).

Similarly, our primary analysis was restricted to pixels lit during the 2017 to 2019 baseline period, which could potentially inflate the estimate of nighttime lights dimming if there existed pixels that were lit in the 2026 comparison period but unlit in the baseline period. Recomputing our analysis to include pixels that were lit in the comparison period but not the baseline period added 1,944 pixels representing 0.6% of the analyzed population, and changing the population-weighted median change in nighttime lights estimate by 0.04 percentage points (Supplementary Table 2).

#### Growth in cause-specific mortality

As a supplementary analysis, we quantified the causes of mortality that grew most from the baseline period of 2017-2019 to the comparison period of 2023-2025. Among causes with at least 400 deaths per year at baseline, peptic ulcer disease and hernia or intestinal obstruction were the fastest growing causes of mortality (Supplementary Figure 1).

## Supplementary Figures and Tables

**Table S1:** Sensitivity of results to the minimum number of baseline months a pixel must be lit.

| **Minimum lit months (of 36)** | **Change in population-weighted median radiance (%)** | **Population-weighted median of per-pixel change (%)** | **Population share with fall ≥ 20%** | **Population share with fall ≥ 40%** | **Population share with fall ≥ 60%** | **Population share with fall ≥ 80%** |
|---|---|---|---|---|---|---|
| 12 | −65.4 | −66.0 | 87.2 | 71.8 | 54.8 | 32.7 |
| 18 | −65.2 | −65.4 | 87.2 | 71.6 | 54.4 | 32.2 |
| 24 (primary) | −64.9 | −64.7 | 87.1 | 71.3 | 53.9 | 31.4 |
| 30 | −64.4 | −64.1 | 87.1 | 71.0 | 53.3 | 30.5 |
| 36 | −63.6 | −62.5 | 87.1 | 70.5 | 52.0 | 28.4 |

**Table S2:** Sensitivity of results to including pixels lit during the 2026 period but not during the baseline 2017-2019 period.

| **Statistic** | **Baseline-lit mask (primary)** | **Baseline- or crisis-lit mask** | **Difference** |
|---|---|---|---|
| Pixels contributing to analysis | 40,702 | 42,646 | +1,944 |
| Population in analysed pixels | 7,189,150 | 7,230,247 | +41,097 |
| Change in population-weighted median radiance (%) | −64.9 | −64.9 | +0.04 |

**Figure S1:**
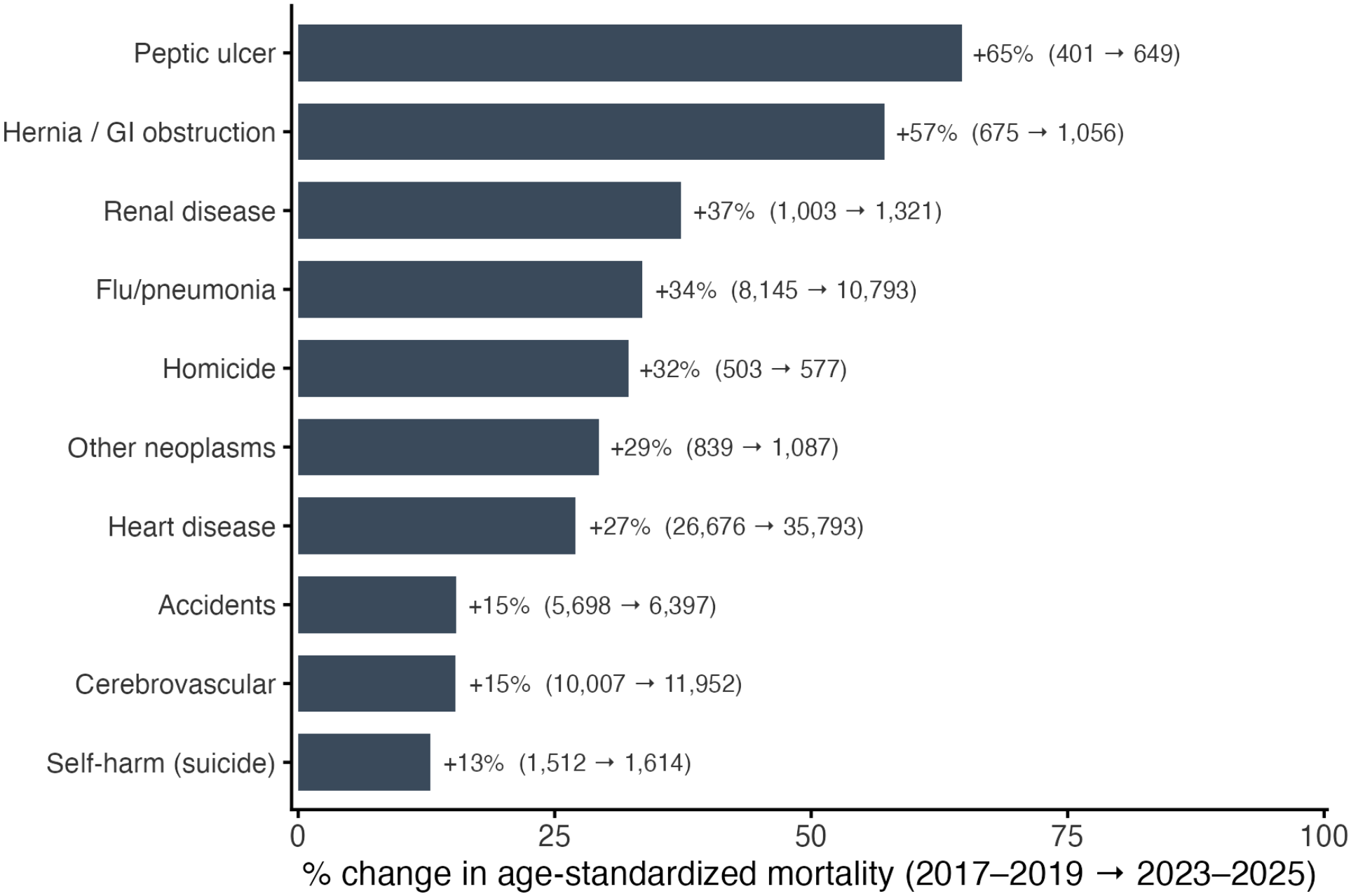
Growth in cause-specific mortality from 2017-2019 to 2023-2025.

## Footnotes

1 United Nations Statistics Division, Energy Statistics Yearbook 2022. https://unstats.un.org/unsd/energystats/pubs/yearbook/2022/09ii.pdf

2 U.S. Energy Information Administration, International Energy Statistics. https://www.eia.gov/international/data/world

